# Histoid Leprosy: A Retrospective Study of the Clinical and Laboratory Evolution of Patients Diagnosed and Treated at a Tertiary Referral Center in the Brazilian Amazon (1990-2010)

**DOI:** 10.64898/2026.12.01.26369425

**Authors:** Nayara Sousa Lopes Petillo, Thiago Mourao Lopes Petillo, Valderiza Lourenco Pedrosa, Antonio Pedro Mendes Schettini, Maria de Fatima Maroja

**Affiliations:** Department of Dermatology and Histopathology, Fundacao de Dermatologia Tropical e Venereologia Alfredo da Matta (FUAM), Manaus, Amazonas, Brazil; School of Medicine, Universidade Federal do Amazonas (UFAM), Manaus, Amazonas, Brazil

**Keywords:** Histoid Leprosy, Lepromatous Leprosy, Mycobacterium leprae, Bacillary Index, Leprosy Reactions, Epidemiology, Amazon

## Abstract

**Background:** Histoid leprosy is a rare, highly bacilliferous clinical and histopathological variant of lepromatous leprosy, historically linked to dapsone resistance and disease relapse, though de novo cases also occur. Epidemiological and longitudinal outcome data on this variant in the Brazilian Amazon remain scarce.

**Objective:** To describe the clinical, epidemiological, bacilloscopic, and histopathological profile, as well as reactional episodes and relapse outcomes, among patients diagnosed with histoid leprosy at a tertiary referral center in Manaus, Brazil, over a 20-year period.

**Methods:** This retrospective, observational, descriptive study reviewed histopathology laboratory logs and medical records of all patients with clinical suspicion or histopathological confirmation of histoid leprosy at Fundacao de Dermatologia Tropical e Venereologia Alfredo da Matta (FUAM) between 1990 and 2010.

**Results:** Thirty-two patients were identified (mean age: 38.0 years), with marked male predominance (87.5%; n = 28) compared to females (12.5%; n = 4). Histopathological confirmation of histoid leprosy was established in 65.6% (n = 21), while 34.4% (n = 11) exhibited classic lepromatous leprosy histology. Fourteen patients (43.8%) presented de novo at initial diagnosis, whereas 18 (56.2%) had a prior history of leprosy treatment, with a mean interval of 6.5 years (range: 1-23 years) between discharge and histoid presentation. At diagnosis (n = 24 recorded), the mean bacillary index (BI) was 3.81 (range: 0-5.75), declining substantially by treatment discharge (n = 19 recorded; 73.7% with BI <= 2.5). Leprosy reactions occurred in 53.1% (n = 17) of patients, predominantly Type 2 erythema nodosum leprosum (43.8%; n = 14). Standard multibacillary multidrug therapy achieved clinical resolution in nearly all patients, with confirmed drug resistance documented in only one case.

**Conclusion:** Histoid leprosy accounted for 32 cases over two decades in this endemic referral center, affecting predominantly adult males and presenting both as late post-treatment relapse and de novo disease. Standard multibacillary multidrug therapy remains effective, underscoring the importance of vigilant post-discharge surveillance and dermatopathological confirmation.

## 1. Introduction

Leprosy remains a significant public health challenge in Brazil, particularly in the Northern region. National epidemiological surveillance recorded 33,955 new cases in 2011 (detection rate of 17.65 per 100,000 inhabitants), of which 61.0% were multibacillary; in the state of Amazonas alone, 587 new cases were reported (16.59 per 100,000 inhabitants), with 58.3% classified as multibacillary (1).

Within the clinical spectrum of lepromatous leprosy, histoid leprosy represents an uncommon, well-demarcated variant first described by Wade in 1963 among patients in the Philippines (2). Clinically, it is characterized by firm, shiny, erythematous-to-skin-colored papules, plaques, and subcutaneous nodules arising over seemingly normal skin, frequently mimicking dermatofibromas, xanthomas, or neurofibromas (2–4). Histopathologically, lesions exhibit circumscribed dermal collections of spindle-shaped histiocytes arranged in an interlacing or storiform pattern, separated from a flattened epidermis by a subepidermal grenz zone (Unna band) and packed with abundant acid-fast bacilli arranged singly or in parallel bundles (5, 6).

Historically, histoid leprosy was predominantly associated with secondary resistance to dapsone monotherapy or irregular treatment regimens (2, 7). However, subsequent cohorts from endemic countries—including a 40-case retrospective series from India by Kaur et al. (8) reporting an incidence of 1.8% among leprosy patients— demonstrated that histoid lesions also emerge de novo in treatment-naive individuals, posing a major reservoir for *Mycobacterium leprae* transmission due to high bacillary loads (8–10).

Because national surveillance databases do not separately track the histoid variant, long-term institutional data from endemic centers in Brazil are scarce (11). Therefore, this study aimed to characterize the epidemiological, clinical, bacilloscopic, and histopathological features, reactional episodes, and therapeutic outcomes of patients diagnosed with histoid leprosy over a 20-year period at a tertiary referral center in the Brazilian Amazon.

## 2. Methods

### 2.1 Study Design and Setting

This retrospective, observational, descriptive study was conducted at Fundacao de Dermatologia Tropical e Venereologia Alfredo da Matta (FUAM), the state reference center for leprosy diagnosis, dermatopathology, and treatment in Manaus, Amazonas, Brazil.

### 2.2 Ethical Considerations

The study protocol was approved by the Research Ethics Committee (Comite de Etica em Pesquisa) of Fundacao Alfredo da Matta (CAAE: 05953112.4.0000.0002). Because the research involved retrospective review of anonymized medical records and laboratory registries, the requirement for individual informed consent was waived.

### 2.3 Study Population and Data Collection

Histopathology laboratory registries at FUAM covering the 20-year period from January 1990 to December 2010 were systematically reviewed to identify all patients with a clinical suspicion or histopathological diagnosis of histoid leprosy. Records with completely missing clinical documentation or inconclusive clinical and histopathological findings were excluded.

Clinical and laboratory variables were extracted from institutional medical charts using a standardized data collection instrument, including patient sex, age, prior history of leprosy and multidrug therapy (MDT), time interval from prior discharge to histoid diagnosis, clinical versus histopathological diagnostic correlation, slit-skin smear bacillary index (BI) at diagnosis and at treatment discharge, occurrence and classification of leprosy reactions (Type 1 reversal reaction or Type 2 erythema nodosum leprosum), and clinical relapse or drug resistance.

### 2.4 Statistical Analysis

Data were tabulated in Microsoft Excel and analyzed using Epi Info software (Centers for Disease Control and Prevention, Atlanta, GA, USA). Descriptive statistics were calculated using absolute and relative frequencies, means, and ranges. Categorical variables were compared using the chi-square test or Fisher’s exact test, with statistical significance set at p < 0.05.

## 3. Results

Between 1990 and 2010, a total of 32 patients with clinical suspicion and/or histopathological confirmation of histoid leprosy were identified. Patient age averaged 38.0 years, with a pronounced predominance of males (87.5%; n = 28) over females (12.5%; n = 4).

Regarding diagnostic correlation, histopathological examination confirmed the characteristic spindle-cell histoid variant in 21 of the 32 cases (65.6%), whereas the remaining 11 cases (34.4%) demonstrated classic lepromatous leprosy (LL) histology on biopsy despite clinical presentation suggestive of histoid nodules (Table 1). Fourteen patients (43.8%) were newly diagnosed (de novo) cases without prior antileprosy therapy, while 18 patients (56.2%) had a documented history of previous leprosy and had undergone one or more prior treatment courses. Among previously treated patients, the mean interval between prior treatment discharge and the diagnosis of histoid leprosy was 6.5 years (range: 1 to 23 years).

**Table 1.** Correlation between initial clinical impression and final histopathological diagnosis among patients evaluated for histoid leprosy (n = 32).

| **Clinical Impression** | **Histopathological Diagnosis** | **Cases (n)** | **Percentage (%)** |
|---|---|---|---|
| Lepromatous leprosy (LL) | Histoid lepromatous leprosy | 13 | 40.6% |
| Histoid lepromatous leprosy | Lepromatous leprosy (LL) | 9 | 28.1% |
| Histoid lepromatous leprosy | Histoid lepromatous leprosy | 6 | 18.8% |
| Resistant subform of LL | Histoid lepromatous leprosy | 2 | 6.3% |
| Histoid lepromatous leprosy | Borderline lepromatous leprosy (BL) | 1 | 3.1% |
| Histoid lepromatous leprosy | LL with leukocytoclastic vasculitis / Type 2 reaction | 1 | 3.1% |
| **Total** |  | **32** | **100.0%** |

Slit-skin smear bacillary index (BI) records at diagnosis were available for 24 patients (8 lacked archived results due to older chart formats or external municipal referral). Diagnostic BI values ranged from 0 to 5.75, with a high overall mean of 3.81 (Table 2). Specifically, 25.0% (6/24) had a BI >= 5.0, 58.3% (14/24) had a BI between 3.0 and 4.75, and 16.7% (4/24) had a BI < 3.0. At treatment discharge, BI data were available for 19 patients (13 lacked discharge smears due to historical archival gaps or loss to follow-up), demonstrating a marked reduction in bacillary burden: 73.7% (14/19) achieved a BI <= 2.5 (including 10.5% achieving complete smear negativity, BI = 0), 21.1% (4/19) had a BI between 3.0 and 3.6, and only 1 patient (5.3%) maintained a BI > 4.0 (4.5), who subsequently experienced lepromatous relapse years later (Table 2).

**Table 2.** Distribution of slit-skin smear bacillary index (BI) at diagnosis (n = 24) and at treatment discharge (n = 19).

| **Bacillary Index (BI)** | **At Diagnosis: n (%)** | **At Discharge: n (%)** |
|---|---|---|
| 0.00 (Negative) | 1 (4.2%) | 2 (10.5%) |
| 0.50 - 1.75 | 2 (8.3%) | 5 (26.3%) |
| 2.00 - 2.50 | 1 (4.2%) | 7 (36.8%) |
| 3.00 - 3.75 | 5 (20.8%) | 4 (21.1%) |
| 4.00 - 4.75 | 9 (37.5%) | 1 (5.3%) |
| 5.00 - 5.75 | 6 (25.0%) | 0 (0.0%) |
| **Total Recorded** | **24 (100.0%)** | **19 (100.0%)** |

Leprosy reactions were documented in 17 of the 32 patients (53.1%), absent in 12 (37.5%), and unrecorded in 3 (9.4%) (Table 3). Type 2 reaction (erythema nodosum leprosum) was the predominant reactional manifestation, occurring alone in 14 patients (43.8% of the cohort; 82.4% of all reactional cases) and concurrently with Type 1 reaction in 1 male patient (3.1%), while isolated Type 1 reaction occurred in 2 male patients (6.3%). Half (50.0%) of all Type 2 reactions and 100.0% of Type 1 reactions occurred during active multidrug therapy. All patients were treated with standard WHO multibacillary multidrug therapy (rifampicin, dapsone, and clofazimine) with favorable clinical involution of nodules; confirmed drug resistance was identified in only a single patient.

**Table 3.** Distribution of leprosy reactional episodes stratified by patient sex (n = 32).

| **Leprosy Reaction Status** | **Female: n (%)** | **Male: n (%)** | **Total: n (%)** |
|---|---|---|---|
| Type 2 reaction (ENL) | 1 (7.1%) | 13 (92.9%) | 14 (43.8%) |
| Type 1 reaction | 0 (0.0%) | 2 (100.0%) | 2 (6.3%) |
| Mixed Type 1 and Type 2 reactions | 0 (0.0%) | 1 (100.0%) | 1 (3.1%) |
| No reaction | 2 (16.7%) | 10 (83.3%) | 12 (37.5%) |
| Not informed in chart | 1 (33.3%) | 2 (66.7%) | 3 (9.4%) |
| **Total** | **4 (12.5%)** | **28 (87.5%)** | **32 (100.0%)** |

## 4. Discussion

Over a 20-year surveillance span at the primary dermatological referral center in the Brazilian Amazon, only 32 cases of histoid leprosy were identified, confirming the rarity of this clinical-pathological entity even in a hyperendemic region. Consistent with international cohorts from India and Latin America (3, 8, 12, 13), our series demonstrated a striking male predominance (87.5%) and concentrated among economically active adults (mean age: 38.0 years).

Notably, while 56.2% of our patients developed histoid lesions following prior antileprosy treatment—with a prolonged mean latency of 6.5 years and up to 23 years after discharge—a substantial proportion (43.8%) presented de novo without any history of dapsone monotherapy or prior MDT. This finding aligns with observations by Kaur et al. (8) and Sehgal et al. (9), reinforcing that histoid leprosy is not exclusively a manifestation of secondary sulfone resistance, but can arise as a primary multibacillary presentation.

Diagnostically, 40.6% of confirmed histoid cases were initially suspected clinically as conventional lepromatous leprosy, whereas 28.1% of clinically suspected histoid cases showed non-histoid lepromatous pathology on biopsy. Because histoid nodules closely resemble benign fibrohistiocytic tumors such as dermatofibromas (2, 6), routine skin biopsy combined with slit-skin smear examination is critical to prevent misdiagnosis and interrupt community transmission from patients harboring high bacillary indices (mean diagnostic BI: 3.81).

Despite high initial bacillary loads and a 53.1% rate of reactional episodes—predominantly Type 2 erythema nodosum leprosum during treatment, as expected in the lepromatous pole (8, 13)—patients responded favorably to standard WHO multibacillary multidrug therapy, with marked bacilloscopic clearance by discharge and confirmed drug resistance in only one case. Limitations of this study include its retrospective design and incomplete archival smear records from early years of the two-decade review; nevertheless, it represents one of the largest longitudinal clinical-epidemiological series of histoid leprosy documented in Northern Brazil.

## 5. Conclusion

Histoid leprosy is an uncommon, highly bacilliferous variant of lepromatous leprosy in the Brazilian Amazon, occurring predominantly in adult men both as late post-treatment relapse and de novo disease. Early histopathological and bacilloscopic recognition is essential to avoid clinical misdiagnosis, and standard multibacillary multidrug therapy provides effective clinical and bacteriological response alongside appropriate management of Type 2 reactions.

## Data Availability

All summary data supporting the findings of this study are included within the manuscript and its tables. The raw anonymized clinical dataset and archival histopathology records are held by the authors and Fundacao de Dermatologia Tropical e Venereologia Alfredo da Matta (FUAM) and are available from the corresponding author upon reasonable request and subject to institutional ethics approval.

## Declarations

### Ethics Approval and Consent to Participate

Approved by the Research Ethics Committee of Fundacao de Dermatologia Tropical e Venereologia Alfredo da Matta (CAAE: 05953112.4.0000.0002). Informed consent was waived due to the retrospective use of anonymized archival medical records.

### Author Contributions

NSLP and TMLP contributed to study conception, medical chart and histopathology registry review, data tabulation, and manuscript drafting. VLP performed the statistical analysis. APMS and MFM supervised the clinical and dermatopathological methodology and critically revised the final manuscript. All authors read and approved the final version.

## Acknowledgments

Preliminary findings of this study were presented as an e-poster (Abstract P-008) at the 18th International Leprosy Congress, Brussels, Belgium, September 16-19, 2013.

